# Emergency Access, Cellular Proximity, and Fatal Outcomes of Agricultural Injuries: Association and Prediction Across Midwestern States

**DOI:** 10.64898/2026.12.17.26370779

**Authors:** Omer Mermer, Alp Zengin, Ibrahim Demir

## Abstract

Rural emergency access is often assumed to affect survival after agricultural injury, but multi-state evidence is limited. We tested whether modeled travel time to the nearest emergency medical services (EMS) station or hospital, distance to a registered tower, and nearest agricultural land cover were associated with death and improved fatality prediction beyond demographic and incident characteristics. We analyzed 2,096 injury records (2012–2023) from media-based surveillance in seven U.S. Midwestern states, with multiple imputation of missing age and gender. Logistic regression with county-clustered standard errors estimated adjusted odds ratios (aORs); eight prediction models were compared using nested county-grouped cross-validation and temporal and leave-one-state-out validation. Overall, 49.5% of records were fatal. Death was associated with older age (aOR 1.17 per 10 years; 95% CI 1.11–1.22), weekend occurrence (aOR 1.32; 95% CI 1.05–1.65), and injury agent. Travel time (aOR 1.05 per 10 minutes; 95% CI 0.94–1.18), tower distance, and land cover showed no statistically significant adjusted associations with death and did not improve discrimination. A logistic model using only age and injury agent had the highest cross-validated area under the receiver operating characteristic curve (AUC, 0.697). All models underestimated the proportion of fatal records in 2020–2023. Age was missing four times as often in non-fatal as in fatal records, and complete-case analysis yielded different estimates for injury agent and state. Evaluating emergency access will require incident-level location and response-time data.

**Highlights:**

- Neither access measure was significantly associated with death after adjustment.
- Age and injury agent alone gave the highest cross-validated AUC (0.697).
- Age was missing for 34% of non-fatal but only 8% of fatal reported injuries.
- Complete-case analysis changed estimates for injury agent and state.
- Incident-level location and EMS response data are needed to assess rural access.

**Graphical Abstract:** 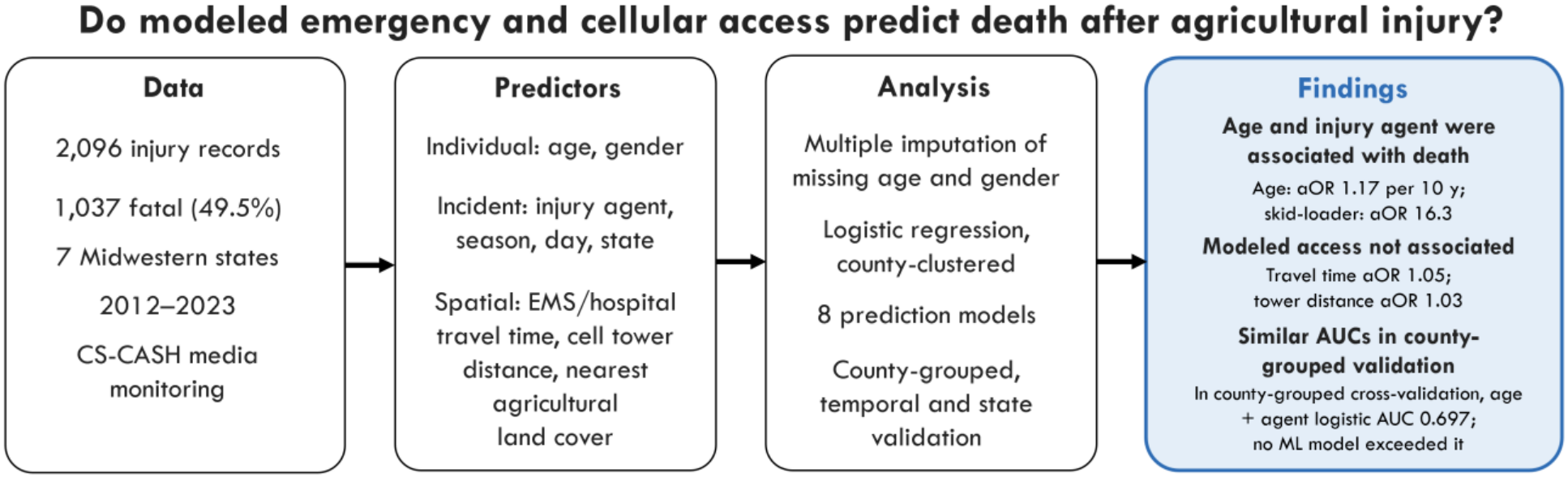

## 1. Introduction

Agriculture consistently ranks among the most hazardous industries in the United States. According to the U.S. Bureau of Labor Statistics (2024), the 2023 fatal work injury rate in farming, fishing, and forestry occupations was 24.4 per 100,000 full-time equivalent workers, roughly seven times the national rate of 3.5. Agricultural injuries can also result in long-term physical disability, catastrophic household economic losses, and acute operational strain on under-resourced rural healthcare facilities (Scott & Sorensen, 2024). Within the Midwestern agricultural heartland, spanning major production states including Iowa, Kansas, Minnesota, Missouri, Nebraska, North Dakota, and South Dakota, occupational hazards are amplified by intensive row-crop cultivation, concentrated animal feeding operations, and the use of high-capacity equipment (Johnson et al., 2021; Ouattara et al., 2023; Satilmis et al., 2026). Farm workers routinely confront hazards from heavy machinery, grain handling systems, and unpredictable livestock behavior under seasonal time pressures.

Despite these hazards, agricultural injury surveillance remains incomplete. An annual congressional appropriations rider limits federal Occupational Safety and Health Administration (OSHA) enforcement on farms that employed at most ten non-family employees at any time in the preceding 12 months and maintained no temporary labor camp during that period (OSHA, 2014, 2024). This limitation can leave gaps in surveillance of small farms. State and federal repositories frequently lack systematic non-fatal injury records, leaving public health researchers and safety engineers dependent on secondary surveillance streams (Gilblom et al., 2024; Murphy et al., 2019). To mitigate this lack of standardized reporting, news media monitoring programs—such as AgInjuryNews and the Central States Center for Agricultural Safety and Health (CS-CASH) surveillance initiative—have emerged as useful sources for tracking agricultural incidents and identifying emerging hazard trends (New-Aaron et al., 2019; Weichelt et al., 2018).

Historically, agricultural injury epidemiology has focused predominantly on identifying risk factors for injury. Extensive investigations have documented the contributory roles of working more than 50 hours per week, operator fatigue, hurried decision-making, chronic medication usage, and complex livestock handling (Jadhav et al., 2015, 2016; Sprince et al., 2003). However, less is known about factors associated with survival after an injury. Agricultural production is characterized by solitary labor in geographically isolated environments, where workers frequently operate tractors or manage storage structures without direct supervision (Etienne et al., 2023). Consequently, the post-incident survival sequence—comprising victim discovery, the transmission of an emergency call for help, emergency medical services (EMS) dispatch, transit through complex rural road networks, and definitive trauma resuscitation—can be delayed at several stages (Alruwaili & Alanazy, 2022; Lerner & Moscati, 2001).

In trauma care, the golden hour concept holds that rapid definitive care within the first hour after injury reduces fatal outcomes and long-term disability. Although its empirical basis has been questioned (Lerner & Moscati, 2001), timely access to care remains a central principle of trauma systems. Across rural regions, gaps in emergency infrastructure can delay care. Rural hospital closures have been associated with longer EMS transport times and out-of-service intervals (Miller et al., 2020). Prior empirical studies in vehicular trauma demonstrate that longer county-level EMS response times are directly associated with increased mortality following motor vehicle collisions (Byrne et al., 2019). In areas with poor cellular coverage, injured people and bystanders may have difficulty calling for help (Etienne, 2024; Karra et al., 2024). A single-state geospatial analysis in Indiana mapped agricultural incidents in relation to EMS locations and cellular infrastructure (Etienne et al., 2024).

A Central States capstone analysis of 308 all-terrain vehicle (ATV) rollovers, tractor rollovers, and machinery entanglements found no significant difference in distance to Level I trauma centers between fatal and non-fatal cases (Schissel, 2023). Ohio EMS records show that some responses to farm locations are delayed by distance (Jepsen et al., 2024). National EMS data also show longer transport times for farm than non-farm pediatric injuries in rural areas (Struble et al., 2024). To our knowledge, no peer-reviewed study has jointly tested road-network travel time to emergency care and cellular proximity, across all injury agents, for associations with fatal outcomes in a multi-state cohort, or evaluated whether such measures improve fatality prediction beyond incident characteristics.

To synthesize these interrelated physical, environmental, and infrastructural variables, some spatial studies have used expert-informed multi-criteria decision-making frameworks. In a companion regional study across the seven-state Midwest, Duran et al. (2026a) applied Analytic Hierarchy Process (AHP) and Geometric-Fuzzy AHP models to generate composite impact indices, assigning substantial weight to road-network EMS travel times and straight-line distances to cell towers. While such Multi-Criteria Decision Analysis (MCDA) formulations provide structured spatial visualization of theoretical community vulnerability (Duran & Demir, 2026; Duran et al., 2026b; Islam et al., 2025), the assigned weights do not establish how strongly modeled access measures are associated with death. Whether area-level spatial access proxies are associated with fatal agricultural injury outcomes remains an open empirical question.

In parallel, data-driven methods ranging from multivariable regression to machine learning (ML) have been widely applied to identify key drivers and predict outcomes in environmental and public health research (Mermer & Demir, 2025; Mermer et al., 2025; Mooney & Pejaver, 2018; Zhang et al., 2026), and ML has increasingly been applied to injury severity, where it relaxes the linearity and distributional assumptions of conventional discrete choice models (Ahmed et al., 2023). Recent safety analytics studies have applied advanced ensemble techniques, including Random Forest (RF), Gradient Boosting (GB), and eXtreme Gradient Boosting (XGB), coupled with SHapley Additive exPlanations (SHAP), to interpret non-linear predictors of agricultural injury severity (Mermer et al., 2026a; 2026b). These investigations identified important predictors, including demographic factors (e.g., operator age, gender), temporal attributes, and specific injury agents (e.g., tractor rollovers, grain entrapments, power take-off entanglements), while a recent machine learning study of injury occurrence among female agricultural operators, based on Central States survey data, found that XGBoost and logistic regression generally agreed (Beseler & Rautiainen, 2025). Nevertheless, these predictive pipelines evaluated incident-level attributes in isolation from geospatial infrastructure data, omitting modeled transit times and cellular network topology.

Furthermore, a critical methodological debate has emerged regarding the comparative utility of complex machine learning architectures versus classical statistical modeling in clinical and safety epidemiology. A systematic review by Christodoulou et al. (2019) found no clear advantage of machine learning algorithms over multivariable logistic regression in clinical risk prediction when validation protocols were rigorously protected against methodological bias. In observational injury surveillance, high algorithmic complexity risks overfitting and can obscure relationships among predictors and outcomes (Van Calster et al., 2019). An additional methodological hazard arises from missing data mechanisms in media-derived repositories. Media reports may provide fewer demographic details for survivors than for people who die. Restricting analyses to complete cases can induce severe selection bias and distort epidemiological associations (Sterne et al., 2009).

To address these interrelated empirical and methodological gaps, this study presents a comprehensive, data-driven investigation linking twelve years of agricultural injury surveillance across seven Midwestern states to geospatial infrastructure layers. The primary contributions and specific objectives of this study are to (1) estimate the adjusted associations of road-network EMS/hospital travel time, cellular tower distance, and nearest agricultural land cover with fatal outcomes using multivariable logistic regression with county-clustered robust standard errors; (2) to evaluate whether adding geospatial predictors improves discrimination beyond age, injury agent, gender, state, season, and day type; (3) benchmark a parsimonious logistic regression model against seven alternative models across county-grouped cross-validation, temporal validation, and leave-one-state-out validation; and (4) assess sensitivity to outcome-dependent missingness through multiple imputation and comprehensive sensitivity testing.

The remainder of this paper is organized as follows. Section 2 describes the data source, variables, geospatial linkage, missing-data handling, statistical analysis, prediction models, and validation framework. Section 3 presents the cohort characteristics, factors associated with fatal outcomes, predictive performance, and robustness analyses. Section 4 discusses the findings in relation to prior evidence and their implications, and Section 5 summarizes the conclusions, limitations, and directions for future research.

## 2. Materials and Methods

### 2.1. Data Source and Study Population

This study used incident records from the Central States Center for Agricultural Safety and Health (CS-CASH) Enhanced Farm and Agricultural Injury Media Monitoring Program (CS-CASH, 2024). CS-CASH identifies agricultural injuries and fatalities through news clipping services and online alerts, then codes and deduplicates eligible reports (New-Aaron et al., 2019). The study area comprised Iowa, Kansas, Minnesota, Missouri, Nebraska, North Dakota, and South Dakota. The TRIPOD+AI reporting guidelines informed the presentation of the prediction models (Collins et al., 2024).

The unit of analysis was the injury record, usually representing one person. When a single agricultural incident involved multiple casualties resulting in discordant outcomes (e.g., one survivor and one fatality), separate records were created for each individual. Multi-casualty incidents lacking disaggregated individual data were retained as single aggregate records. The study period ran from January 1, 2012, through December 31, 2023. Data cleaning proceeded in four steps. We excluded (1) records outside the study window (year 2024, *n* = 9); (2) records missing date information (incident month or day, *n* = 1); (3) exact duplicate records (*n* = 3); and (4) records whose injury description contradicted the coded outcome (*n* = 3). The primary cohort comprised 2,096 injury records from 1,925 unique incidents (records sharing a date and location) distributed across 507 Midwestern counties (Figure 1).

**Figure 1.**
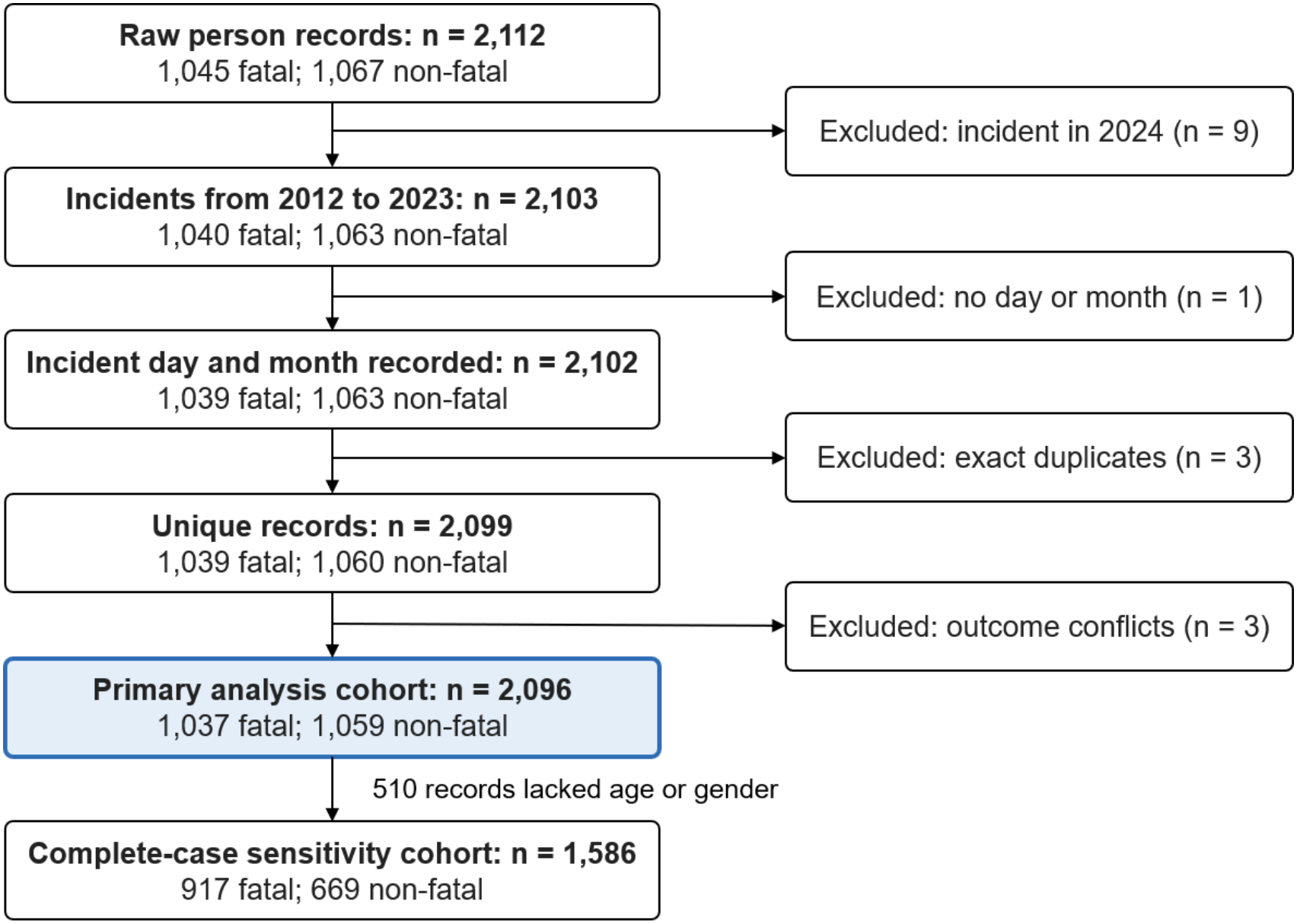
Selection process for the data analysis cohort.

### 2.2. Variables, Geospatial Linkage, and Missing Data

Predictors included individual and incident characteristics and area-level geospatial measures.

#### Individual Demographics and Incident Attributes

Individual attributes included victim age (modeled as a continuous variable scaled per 10-year increment) and gender (female vs. male). We recorded the state of occurrence. Temporal variables included season—winter (December–February), spring (March–May), summer (June–August), autumn (September–November)—and day type (weekend vs. weekday). Injury agents were harmonized into eight mutually exclusive categories: tractor, roadway collision, all-terrain vehicle/utility task vehicle (ATV/UTV), skid-loader, grain bin entrapment/engulfment, livestock handling, machinery entanglement/power take-off (PTO), and other/unspecified mechanisms. Roadway collisions served as the reference category.

#### Network-Based Healthcare Access

Modeled travel time was quantified using datasets on EMS stations and acute care hospitals from the Homeland Infrastructure Foundation-Level Data (HIFLD, 2023) program. Shortest-path travel times along the navigable U.S. road network were computed within ArcGIS Network Analyst. Origins were placed at the geocoded location of the reported town, or at the county centroid when only the county was reported (51 records). The primary metric, EMS/hospital travel time, was defined as the minimum modeled driving time (in minutes, scaled per 10-minute increment) to the nearest facility in the dataset (EMS station or acute care hospital).

#### Cellular Communication Proximity

Potential cellular accessibility was modeled using the Federal Communications Commission (FCC, 2024) Antenna Structure Registration (ASR) database. Planar Euclidean distance (in kilometers, scaled per 5-km increment) from each incident origin to the nearest registered antenna tower in the study dataset was calculated. This distance measures proximity to infrastructure. It does not establish whether cellular service was available at the injury site.

#### Agricultural Production Context

Land cover was characterized using the USDA National Agricultural Statistics Service (NASS) Cropland Data Layer (CDL) for each incident year (USDA NASS, 2024). Reported locations were linked to annual 30-meter land cover rasters and classified into seven predominant agro-ecological categories: corn, soybean, alfalfa, other hay, herbaceous wetlands, wheat, and other minor crops.

#### Outcome Variable

The outcome was coded as fatal (*Y* = 1) or non-fatal (*Y* = 0). Non-fatal records described injuries with no reported death. Because clinical severity, treatment, and hospitalization were not consistently reported, non-fatal injuries could not be graded further.

#### Missing Data

Age was missing for 443 records (21.1%), and gender was missing for 156 records (7.4%). Missingness varied by outcome. Age was omitted in 33.9% (*n* = 359) of non-fatal injuries but only 8.1% (*n* = 84) of fatal records. To reduce potential selection bias and loss of precision in the association analysis, multiple imputation by chained equations (MICE) was performed under the missing at random (MAR) assumption, following the fully conditional specification described by van Buuren and Groothuis-Oudshoorn (2011). Imputation models were constructed using predictive mean matching (PMM, 5 nearest donor cases) for victim age and binary logistic regression for gender. The imputation specification included the binary outcome, categorical injury agent, an explicit outcome × injury agent interaction term, state, season, day type, agricultural land cover, travel time, cell tower distance, incident calendar year, and the natural logarithm of casualty count.

A total of 40 imputed datasets were generated, each after 10 iterations of the chained-equation algorithm. The chained-equation routine was implemented in Python with NumPy. In each iteration, age was imputed by predictive mean matching, with linear regression coefficients drawn from a bootstrap sample of observed cases to reflect parameter uncertainty, and gender was drawn from a logistic regression fitted to a bootstrap sample. Logistic regression models, cluster-robust standard errors, and Rubin’s rules for pooling estimates across imputed datasets (Rubin, 1987) were likewise implemented in NumPy and SciPy. Table 1 summarizes the outcome and all nine predictors for the full cohort and by outcome. Fatal records had higher median ages, slightly longer modeled travel times, and greater tower distances than non-fatal records, and the distribution of injury agents differed markedly between outcomes.

**Table 1.** Descriptive statistics for the outcome and predictors, overall and by outcome. Categorical variables are shown as n (%). The p values are from Mann–Whitney U and chi-square tests for continuous and categorical variables, respectively. Percentages are column-based overall and row-based by outcome, except for missing age (column-based). Age summaries use the 1,653 records with recorded age, and the gender test excludes missing values.

| **Variable** | **Category or Statistic** | **Total<br>(n = 2,096)** | **Fatal<br>(n = 1,037)** | **Non-fatal<br>(n = 1,059)** | ***p*** |
|---|---|---|---|---|---|
| Outcome (target) | Fatal | 1,037 (49.5) |  |  |  |
|  | Non-fatal | 1,059 (50.5) |  |  |  |
| Age, years | Mean (SD) | 49.9 (23.0) | 53.2 (22.7) | 45.4 (22.6) |  |
|  | Median (IQR) | 54.0 (31.0–68.0) | 59.0 (37.0–70.0) | 49.0 (26.0–62.0) | <0.001 |
|  | Range | 1–96 | 1–96 | 2–96 |  |
|  | Missing, n (% of column) | 443 (21.1) | 84 (8.1) | 359 (33.9) | <0.001 |
| EMS/hospital travel time, min | Mean (SD) | 14.5 (9.4) | 15.0 (9.6) | 14.1 (9.2) |  |
|  | Median (IQR) | 14.5 (5.3–20.8) | 14.9 (5.4–21.2) | 14.1 (5.1–20.5) | 0.055 |
|  | Range | 0.3–56.2 | 0.4–51.1 | 0.3–56.2 |  |
| Distance to nearest cell tower, km | Mean (SD) | 6.9 (5.5) | 7.2 (5.5) | 6.6 (5.4) | 0.008 |
|  | Median (IQR) | 5.5 (2.3–10.4) | 5.9 (2.4–10.7) | 5.2 (2.1–10.0) |  |
|  | Range | 0.1–29.4 | 0.1–29.1 | 0.1–29.4 |  |
| Injury agent | ATV/UTV | 157 (7.5) | 95 (60.5) | 62 (39.5) | <0.001 |
|  | Entanglement | 121 (5.8) | 36 (29.8) | 85 (70.2) |  |
|  | Grain bin | 136 (6.5) | 82 (60.3) | 54 (39.7) |  |
|  | Livestock | 56 (2.7) | 33 (58.9) | 23 (41.1) |  |
|  | Other/unspecified | 479 (22.9) | 304 (63.5) | 175 (36.5) |  |
|  | Roadway | 613 (29.2) | 164 (26.8) | 449 (73.2) |  |
|  | Skid-loader | 37 (1.8) | 30 (81.1) | 7 (18.9) |  |
|  | Tractor | 497 (23.7) | 293 (59.0) | 204 (41.0) |  |
| Gender | Female | 223 (10.6) | 84 (37.7) | 139 (62.3) | <0.001 |
|  | Male | 1,717 (81.9) | 898 (52.3) | 819 (47.7) |  |
|  | Missing | 156 (7.4) | 55 (35.3) | 101 (64.7) |  |
| State | Iowa | 524 (25.0) | 260 (49.6) | 264 (50.4) | 0.177 |
|  | Kansas | 203 (9.7) | 109 (53.7) | 94 (46.3) |  |
|  | Minnesota | 430 (20.5) | 193 (44.9) | 237 (55.1) |  |
|  | Missouri | 376 (17.9) | 179 (47.6) | 197 (52.4) |  |
|  | Nebraska | 306 (14.6) | 155 (50.7) | 151 (49.3) |  |
|  | North Dakota | 158 (7.5) | 85 (53.8) | 73 (46.2) |  |
|  | South Dakota | 99 (4.7) | 56 (56.6) | 43 (43.4) |  |
| Season | Autumn | 632 (30.2) | 297 (47.0) | 335 (53.0) | 0.362 |
|  | Spring | 501 (23.9) | 250 (49.9) | 251 (50.1) |  |
|  | Summer | 683 (32.6) | 354 (51.8) | 329 (48.2) |  |
|  | Winter | 280 (13.4) | 136 (48.6) | 144 (51.4) |  |
| Day type | Weekday | 1,583 (75.5) | 763 (48.2) | 820 (51.8) | 0.045 |
|  | Weekend | 513 (24.5) | 274 (53.4) | 239 (46.6) |  |
| Nearest agricultural land cover | Alfalfa | 164 (7.8) | 80 (48.8) | 84 (51.2) | 0.198 |
|  | Corn | 438 (20.9) | 199 (45.4) | 239 (54.6) |  |
|  | Herbaceous wetlands | 485 (23.1) | 239 (49.3) | 246 (50.7) |  |
|  | Other crops | 81 (3.9) | 33 (40.7) | 48 (59.3) |  |
|  | Other hay | 478 (22.8) | 248 (51.9) | 230 (48.1) |  |
|  | Soybean | 362 (17.3) | 191 (52.8) | 171 (47.2) |  |
|  | Wheat | 88 (4.2) | 47 (53.4) | 41 (46.6) |  |

### 2.3. Statistical Analysis

Cohort characteristics were summarized by outcome as means with standard deviations, medians with interquartile ranges (IQRs), and ranges for continuous variables and counts with percentages for categorical variables. Observed values were compared with Mann–Whitney U and chi-square tests. Crude odds ratios (cORs) and adjusted odds ratios (aORs) with 95% confidence intervals (CIs) were estimated with logistic regression, and the adjusted model included all individual, temporal, and geospatial predictors simultaneously. Categorical predictors were entered as indicator variables, with roadway incidents, male gender, Iowa, spring, weekdays, and corn as reference categories. Age was scaled per 10 years, travel time per 10 minutes, and tower distance per 5 km.

Because records from the same county share infrastructure and reporting environments, cluster-robust (sandwich) standard errors were computed with counties as clusters. Estimates and variances were combined across the 40 imputed datasets using Rubin’s rules, and predictors with multiple categories, as well as travel time and tower distance together, were evaluated with pooled multivariate Wald tests. Residual spatial autocorrelation was assessed with Moran’s I applied to Pearson residuals from the adjusted model, averaged across imputations, using a 50-km distance-band weight matrix and 499 random permutations (Moran, 1950). All tests were two-sided with α = 0.05, and no adjustment was made for multiple comparisons.

### 2.4. Prediction Models

Eight classifiers were developed to predict a fatal outcome (Appendix A, Table A1). They were chosen to span increasing complexity, from a two-predictor regression to non-linear tree ensembles and a neural network. Except for the baseline, all models received the same nine candidate predictors: age, gender, EMS/hospital travel time, tower distance, injury agent, state, season, day type, and nearest agricultural land cover. Within each training fold, continuous predictors were standardized to zero mean and unit variance and categorical predictors were one-hot encoded. Scaling and encoding parameters were estimated on training data only and then applied to the corresponding test fold.

Three logistic regression models were included. (1) The baseline model used only age and injury agent. It served as the reference because these two variables showed strong associations with death in the regression analysis. (2) The full logistic model included all nine predictors without penalization, providing a direct additive comparison with the baseline. (3) The penalized logistic model added an L2 (ridge) penalty to the log-likelihood, shrinking coefficients toward zero to reduce overfitting and stabilize estimates for sparse categories such as skid-loader incidents (le Cessie & van Houwelingen, 1992). Its inverse regularization strength was tuned.

Four tree-based ensembles were included. (4) Random forest averages the predicted probabilities of many decision trees, each grown on a bootstrap sample of records with a random subset of predictors considered at each split, which reduces variance relative to a single tree (Breiman, 2001; Granata et al., 2022). Forests of 200 trees were grown, and maximum depth, minimum leaf size, and the fraction of predictors considered per split were tuned. (5) Gradient boosting builds shallow trees sequentially, with each new tree fitted to the gradient of the log-loss of the current ensemble (Friedman, 2001; Mukarram et al., 2026). The number of trees, learning rate, tree depth, and row subsampling fraction were tuned. (6) Histogram gradient boosting follows the same principle but bins continuous predictors before split finding, which speeds training, and grows trees leaf-wise with an explicit L2 penalty, in a manner similar to LightGBM (Ke et al., 2017; Chen et al., 2026).

The number of boosting iterations, learning rate, maximum number of leaves, and L2 penalty were tuned. (7) AdaBoost combines depth-one decision trees (stumps) and increases the weight of records misclassified by earlier learners, so that later learners concentrate on difficult cases (Freund & Schapire, 1997). The number of learners and learning rate were tuned. (8) The multilayer perceptron is a feed-forward neural network with fully connected hidden layers and rectified linear unit activations, trained by backpropagation (Rumelhart et al., 1986; Bayar et al., 2009) with the Adam optimizer (Kingma & Ba, 2015). Training stopped early when log-loss on an internal 10% validation split did not improve for 10 consecutive epochs, up to a maximum of 400 epochs. The hidden-layer architecture, L2 weight penalty, and initial learning rate were tuned.

Hyperparameters were tuned by randomized search (Bergstra & Bengio, 2012). Twelve configurations were sampled from the search spaces in Table A1, or all configurations when fewer were available, and the configuration with the lowest mean log-loss across three inner cross-validation folds was selected. Log-loss was used because it rewards accurate probability estimates rather than classification at a single threshold. The baseline and full logistic models had no tunable hyperparameters. All models were implemented in Python with scikit-learn.

### 2.5. Model Validation, Performance Evaluation, and Sensitivity Analyses

Model performance was estimated with nested cross-validation (Varma & Simon, 2006). The outer loop used five county-grouped folds, repeated three times with different random partitions, so that all records from a county appeared in either the training or the test fold but never both. This kept records from the same county together. Hyperparameters were tuned within each outer training set as described in Section 2.4, and out-of-fold predicted probabilities were averaged across the three repeats. Missing age and gender were imputed within each training fold from the other predictors, without using the outcome, and the fitted imputation models were then applied to the test fold. Imputed ages were drawn as whole years and gender as binary values with random variation. Model discrimination was quantified using the area under the receiver operating characteristic curve (AUC). Overall probabilistic error was assessed using the Brier score:

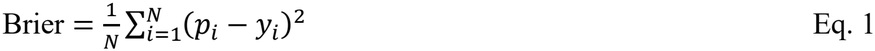

where N is the number of records, *p_i_* is the predicted probability of death and *y_i_* is the observed outcome for record i. Lower Brier scores indicate more accurate predictions.

Calibration was evaluated using the calibration slope and observed-versus-expected decile risk plots (Van Calster et al., 2019). Macro-F1 score, sensitivity, and specificity were calculated at a decision threshold of 0.50. Confidence intervals for each metric and for differences in AUC and Brier score relative to the baseline were estimated from 1,000 bootstrap resamples of counties. The incremental value of geospatial predictors was assessed by comparing cross-validated logistic models containing core predictors (age, injury agent, gender, state, season, and day type) with and without travel time, tower distance, and nearest agricultural land cover. We assessed transportability across time and across states.

#### Temporal Validation

Models were trained on historical records from 2012–2019 (*n* = 1,533) and evaluated on later records from 2020–2023 (*n* = 563).

#### Geographic Validation (Leave-One-State-Out)

Models were iteratively trained on six states and evaluated on the held-out seventh state in turn, with hyperparameters retuned within each training set. Ten sensitivity scenarios were evaluated: (1) complete-case analysis (n = 1,586); (2) restricting to adults aged ≥18 years (n = 1,840); (3) excluding roadway collisions (n = 1,483); (4) excluding records located only to a county (n = 2,045); (5) evaluating hospital travel time alone; (6) adjusting for the number of people involved; (7) retaining the first record per incident (n = 1,925); (8) excluding six same-accident fatal and non-fatal pairs with matching age and gender (n = 2,084); (9) increasing imputed ages by 10 years; and (10) decreasing imputed ages by 10 years. Analyses were conducted in Python using NumPy 2.5.3, pandas 3.0.5, SciPy 1.18.1, and scikit-learn 1.9.1.

## 3. Results

### 3.1. Cohort Characteristics and Missing Data

The primary cohort comprised 2,096 injury records from 1,925 incidents, defined by a shared date and location, across 507 counties. Overall, 1,037 records (49.5%) were fatal. The median recorded age was 54 years (IQR 31–68), and fatal cases were older than non-fatal cases (median 59 vs. 49 years). Of the 1,940 records with recorded gender, 1,717 (88.5%) were coded as male, and the fatal share was higher among males than females (52.3% vs. 37.7%). Roadway (29.2%), tractor (23.7%), and other/unspecified (22.9%) incidents were the most common agents.

The fatal share varied widely by mechanism, from 26.8% for roadway and 29.8% for entanglement incidents to 60.3% for grain bin, 60.5% for ATV/UTV, and 81.1% for skid-loader incidents. Across states, the fatal share ranged from 44.9% in Minnesota to 56.6% in South Dakota, although these differences were not statistically significant (p = 0.177). Weekend incidents were more often fatal than weekday incidents (53.4% vs. 48.2%; p = 0.045), whereas season and nearest agricultural land cover showed no significant differences. Median modeled EMS/hospital travel time was 14.5 minutes (IQR 5.3–20.8), and median distance to the nearest tower was 5.5 km (IQR 2.3–10.4). Both were slightly greater for fatal than for non-fatal records (14.9 vs. 14.1 minutes; 5.9 vs. 5.2 km).

Missing demographic data were strongly related to outcome. Age was missing for 359 non-fatal records (33.9%) but only 84 fatal records (8.1%), and gender was missing for 101 of 1,059 non-fatal records (9.5% of non-fatal; 64.7% of missing-gender records) and 55 of 1,037 fatal records (5.3% of fatal; 35.3% of missing-gender records). Age was missing more often in non-fatal records for every injury agent (Figure 2). The gap was largest for entanglement, where age was missing for 47.1% of non-fatal records and none of the fatal records, followed by grain bin (48.1% vs. 8.5%) and other/unspecified incidents (48.0% vs. 9.9%), and it was smallest for roadway incidents (28.3% vs. 11.6%). Age and gender were both recorded for 1,586 records (75.7%). Because incomplete records were predominantly non-fatal, the fatal share was 57.8% among complete cases compared with 49.5% in the full cohort, so restricting the analysis to complete records would have produced a selected sample.

**Figure 2.**
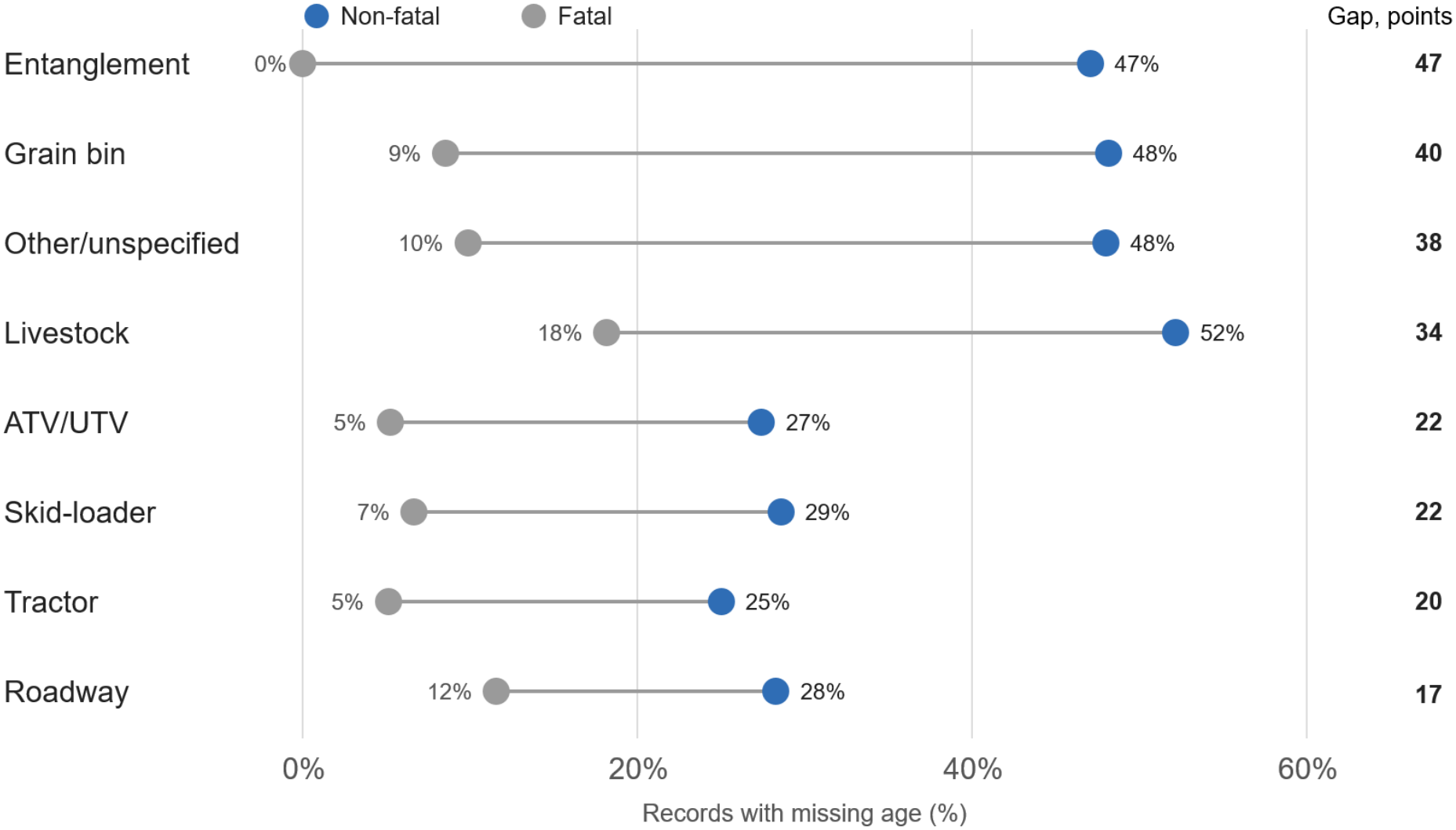
Missing age by injury agent and outcome (n = 2,096). Percentages are rounded to whole numbers; gaps in percentage points are computed from unrounded percentages and may therefore differ by one point from the difference between the rounded labels.

### 3.2. Factors Associated with Fatal Outcomes

After adjustment for all other predictors, each 10-year increase in age was associated with 17% higher odds of death (aOR 1.17; 95% CI 1.11–1.22), almost identical to the crude association (cOR 1.16). Injury agent was strongly associated with outcome (joint p < 0.001; Table 2). Compared with roadway incidents, the odds of death were highest for skid-loader incidents (aOR 16.27; 95% CI 6.77–39.07), followed by other/unspecified (aOR 4.79; 95% CI 3.55–6.45), ATV/UTV (aOR 4.20; 95% CI 2.77–6.38), grain bin (aOR 4.16; 95% CI 2.75–6.31), livestock (aOR 3.43; 95% CI 1.87–6.29), and tractor incidents (aOR 3.42; 95% CI 2.57–4.56). Entanglement incidents did not differ significantly from roadway incidents (aOR 1.41; 95% CI 0.89–2.24). Weekend occurrence was associated with 32% higher odds of death than weekday occurrence (aOR 1.32; 95% CI 1.05–1.65).

**Table 2.** Crude and adjusted odds ratios (95% CI) for a fatal outcome, pooled across 40 imputed datasets with county-clustered standard errors. The adjusted model includes all predictors shown.

| **Predictor** | **Level** | **Crude OR (95% CI)** | **Adjusted OR (95% CI)** | ***p*** | **Joint p** |
|---|---|---|---|---|---|
| Age, per 10 years |  | 1.16 (1.11–1.22) | 1.17 (1.11–1.22) | <0.001 | <0.001 |
| EMS/hospital travel time, per 10 min |  | 1.10 (1.00–1.22) | 1.05 (0.94–1.18) | 0.365 | 0.365 |
| Cell tower distance, per 5 km |  | 1.10 (1.01–1.20) | 1.03 (0.93–1.13) | 0.583 | 0.583 |
| Injury agent | Roadway (ref.) | 1.00 | 1.00 |  | <0.001 |
|  | ATV/UTV | 4.20 (2.84–6.19) | 4.20 (2.77–6.38) | <0.001 |  |
|  | Entanglement | 1.16 (0.74–1.82) | 1.41 (0.89–2.24) | 0.145 |  |
|  | Grain bin | 4.16 (2.77–6.23) | 4.16 (2.75–6.31) | <0.001 |  |
|  | Livestock | 3.93 (2.22–6.94) | 3.43 (1.87–6.29) | <0.001 |  |
|  | Other/unspecified | 4.76 (3.57–6.34) | 4.79 (3.55–6.45) | <0.001 |  |
|  | Skid-loader | 11.73 (5.13–26.81) | 16.27 (6.77-39.07) | <0.001 |  |
|  | Tractor | 3.93 (2.97–5.20) | 3.42 (2.57–4.56) | <0.001 |  |
| Female vs male |  | 0.53 (0.40–0.72) | 0.86 (0.60–1.21) | 0.379 | 0.379 |
| State | Iowa (ref.) | 1.00 | 1.00 |  | 0.298 |
|  | Kansas | 1.18 (0.83–1.66) | 1.26 (0.85–1.86) | 0.247 |  |
|  | Minnesota | 0.83 (0.61–1.12) | 0.78 (0.56–1.11) | 0.165 |  |
|  | Missouri | 0.92 (0.67–1.28) | 0.93 (0.67–1.30) | 0.678 |  |
|  | Nebraska | 1.04 (0.77–1.42) | 1.01 (0.71–1.43) | 0.957 |  |
|  | North Dakota | 1.18 (0.79–1.77) | 1.21 (0.76–1.90) | 0.419 |  |
|  | South Dakota | 1.32 (0.81–2.16) | 1.21 (0.72–2.02) | 0.469 |  |
| Season | Spring (ref.) | 1.00 | 1.00 |  | 0.794 |
|  | Autumn | 0.89 (0.70–1.14) | 1.01 (0.77–1.33) | 0.950 |  |
|  | Summer | 1.08 (0.84–1.38) | 1.05 (0.81–1.37) | 0.714 |  |
|  | Winter | 0.95 (0.69–1.30) | 0.91 (0.65–1.27) | 0.566 |  |
| Day type | Weekday (ref.) | 1.00 | 1.00 |  | 0.016 |
|  | Weekend | 1.23 (1.00–1.52) | 1.32 (1.05–1.65) | 0.016 |  |
| Nearest agricultural land cover | Corn (ref.) | 1.00 | 1.00 |  | 0.432 |
|  | Alfalfa | 1.14 (0.77–1.71) | 1.10 (0.72–1.68) | 0.654 |  |
|  | Herb. wetlands | 1.17 (0.88–1.55) | 1.21 (0.88–1.66) | 0.232 |  |
|  | Other crops | 0.83 (0.50–1.36) | 0.78 (0.44–1.36) | 0.374 |  |
|  | Other hay | 1.29 (0.97–1.73) | 1.21 (0.89–1.65) | 0.233 |  |
|  | Soybean | 1.34 (1.01–1.78) | 1.30 (0.95–1.78) | 0.095 |  |
|  | Wheat | 1.38 (0.85–2.23) | 1.17 (0.71–1.94) | 0.539 |  |

Neither access measure showed a statistically significant association with death after adjustment. Figure 3 places the adjusted estimates on a common logarithmic scale: the confidence intervals for both access measures include 1, whereas those for most injury agents lie well above 1. Crude associations for EMS/hospital travel time (cOR 1.10 per 10 minutes; 95% CI 1.00–1.22) and tower distance (cOR 1.10 per 5 km; 95% CI 1.01–1.20) were attenuated after adjustment to aOR 1.05 (95% CI 0.94–1.18) and aOR 1.03 (95% CI 0.93–1.13), respectively, and the two measures were not jointly significant (p = 0.450). Nearest agricultural land cover (joint p = 0.432), season (p = 0.794), and state (p = 0.298) also showed no statistically significant association with death. The lower crude odds of death among females (cOR 0.53; 95% CI 0.40–0.72) were attenuated after adjustment (aOR 0.86; 95% CI 0.60–1.21). Residual spatial autocorrelation in the adjusted model was weak and not statistically significant (Moran’s I = 0.008; p = 0.102).

**Figure 3.**
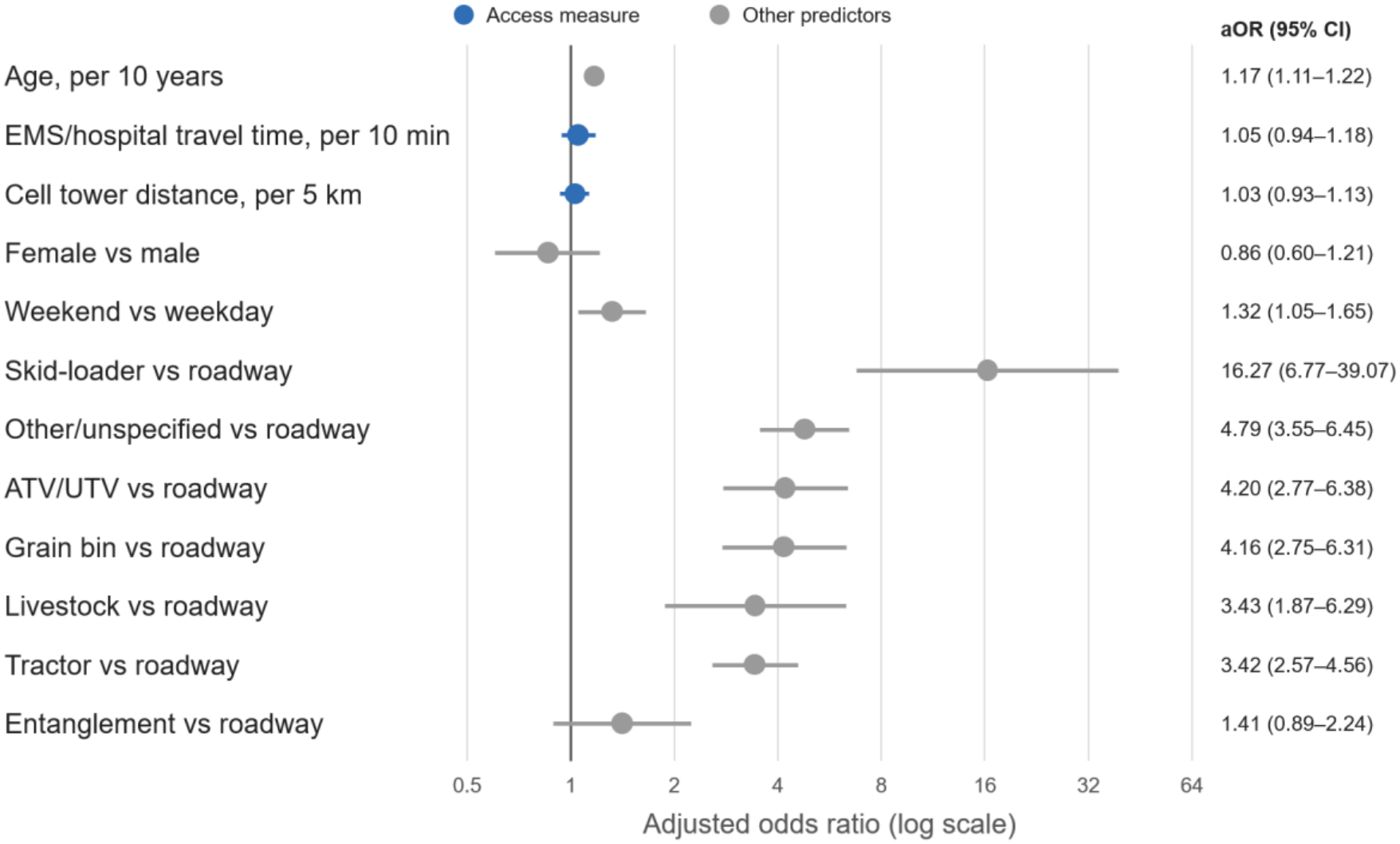
Adjusted odds ratios for death. Estimates are pooled across 40 imputed datasets, and the model also includes state, season, and nearest agricultural land cover.

### 3.3. Predictive Performance and Incremental Value of Geospatial Predictors

The baseline logistic model using only age and injury agent achieved an AUC of 0.697 (95% CI 0.674–0.721) and a Brier score of 0.220 (95% CI 0.212–0.228; Table 3). No other model had a higher cross-validated AUC. AUCs for the remaining seven models ranged from 0.686 to 0.694, and differences from the baseline ranged from −0.011 to −0.002. Confidence intervals for these differences included zero for all five machine learning models, whereas the full and penalized logistic models had slightly lower AUCs than the baseline (−0.010 and −0.011). Brier scores (0.220–0.223) and macro-F1 scores (0.640–0.650) were nearly identical across models. At a 0.5 threshold, sensitivity exceeded specificity for all models. AdaBoost had the highest sensitivity (0.811) but the lowest specificity (0.502), whereas the multilayer perceptron had the highest specificity (0.580) and the lowest sensitivity (0.705).

**Table 3.** Performance in nested, county-grouped cross-validation. AUC differences are relative to the age and injury agent model. Sensitivity and specificity use a 0.5 probability threshold.

| **Model** | **AUC (95% CI)** | **AUC difference vs baseline (95% CI)** | **Brier score (95% CI)** | **Calibration slope (95% CI)** | **Macro-F1 (95% CI)** | **Sensitivity** | **Specificity** | **Complete-case AUC (95% CI)** |
|---|---|---|---|---|---|---|---|---|
| Logistic: age + agent (baseline) | 0.697 (0.674–0.721) | Reference | 0.220 (0.212–0.228) | 0.98 (0.85–1.14) | 0.650 (0.628–0.674) | 0.765 | 0.545 | 0.722 (0.695–0.750) |
| Gradient boosting | 0.694 (0.670–0.720) | −0.002 (−0.011 to 0.007) | 0.221 (0.214–0.227) | 1.19 (1.03–1.38) | 0.640 (0.618–0.666) | 0.772 | 0.521 | 0.724 (0.697–0.751) |
| Histogram gradient boosting | 0.693 (0.669–0.718) | −0.004 (−0.013 to 0.006) | 0.221 (0.214–0.227) | 1.21 (1.04–1.40) | 0.646 (0.622–0.670) | 0.773 | 0.530 | 0.722 (0.694–0.749) |
| Random forest | 0.692 (0.667–0.717) | −0.005 (−0.015 to 0.005) | 0.222 (0.215–0.228) | 1.15 (0.98–1.33) | 0.642 (0.619–0.667) | 0.779 | 0.519 | 0.719 (0.691–0.746) |
| AdaBoost | 0.689 (0.665–0.715) | −0.008 (−0.017 to 0.002) | 0.221 (0.213–0.227) | 1.07 (0.92–1.23) | 0.647 (0.624–0.672) | 0.811 | 0.502 | 0.722 (0.695–0.749) |
| Logistic: all predictors | 0.687 (0.662–0.713) | −0.010 (−0.020 to −0.0004) | 0.222 (0.214–0.230) | 0.90 (0.77–1.04) | 0.645 (0.623–0.668) | 0.731 | 0.565 | 0.718 (0.690–0.745) |
| Multilayer perceptron | 0.686 (0.661–0.713) | −0.010 (−0.023 to 0.002) | 0.223 (0.215–0.230) | 0.92 (0.79–1.08) | 0.641 (0.620–0.664) | 0.705 | 0.580 | 0.713 (0.685–0.740) |
| Penalized logistic | 0.686 (0.661–0.712) | −0.011 (−0.021 to −0.001) | 0.222 (0.215–0.229) | 1.01 (0.87–1.18) | 0.644 (0.622–0.668) | 0.729 | 0.565 | 0.716 (0.688–0.744) |

The baseline model was well calibrated in cross-validation (calibration slope 0.98; 95% CI 0.85–1.14), with observed fatal shares close to the line of perfect calibration across most deciles of predicted risk (Figure 4). Gradient boosting and histogram gradient boosting had calibration slopes above 1 (1.19 and 1.21; Table 3). Figure 4 shows this pattern for gradient boosting: its decile mean predictions ranged from 25.3% to 68.6%, whereas the corresponding observed fatal shares ranged from 21.4% to 79.0%, so its predictions were too moderate at both ends. The full logistic model had a slope below 1 (0.90), suggesting that its predictions may have been too extreme. When models were developed and evaluated in complete cases only, AUCs were higher (0.713–0.724) but remained similar across models, which may reflect differences in sample composition.

**Figure 4.**
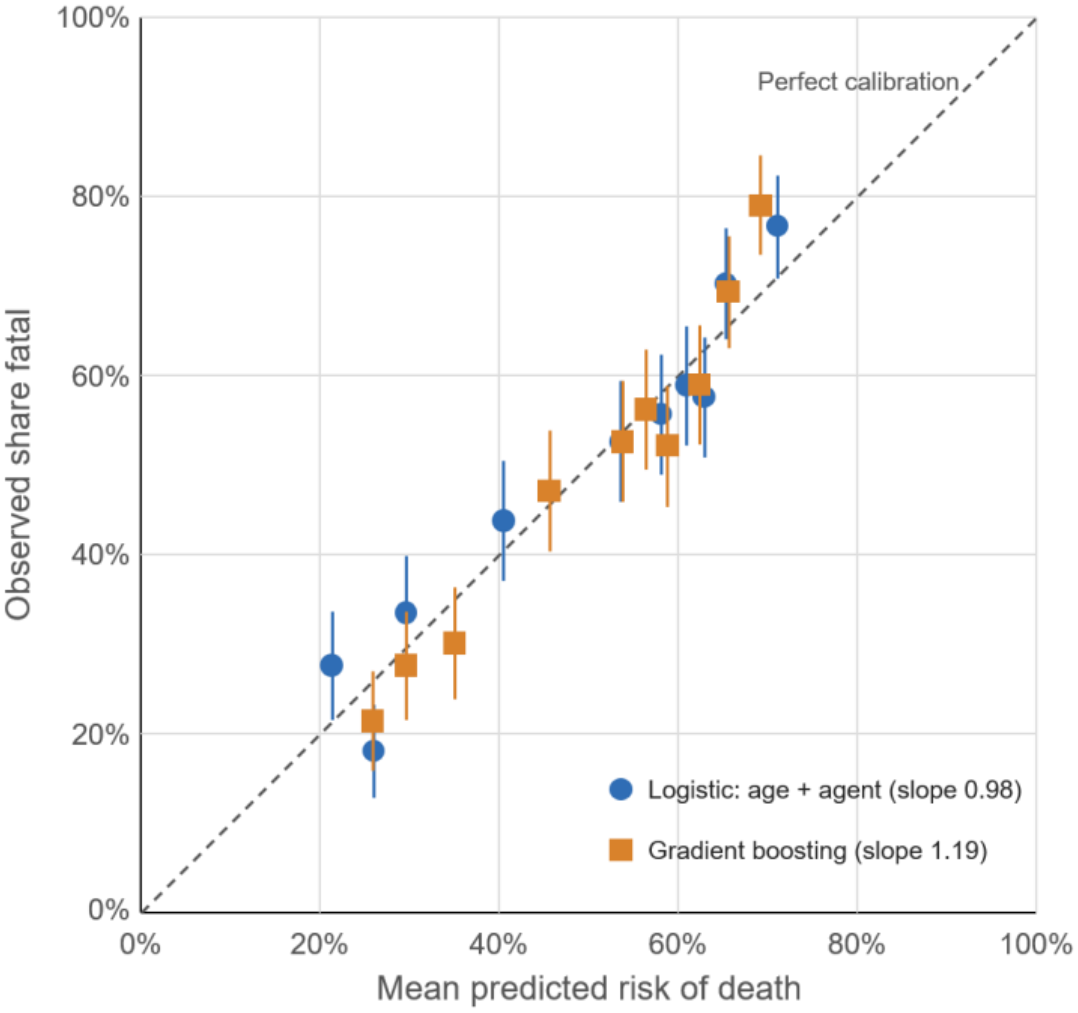
Calibration of the baseline logistic model and gradient boosting across deciles of predicted risk in nested, county-grouped cross-validation, with 95% CIs.

Adding EMS/hospital travel time and tower distance to a logistic model containing age, injury agent, gender, state, season, and day type did not improve prediction. The AUC changed from 0.689 to 0.687 (difference −0.002; 95% CI −0.005 to 0.001), and the Brier score was essentially unchanged (0.2214 vs. 0.2216). Adding nearest agricultural land cover also produced no improvement (AUC difference −0.003; 95% CI −0.009 to 0.003).

### 3.4. Temporal, Geographic, and Sensitivity Analyses

Discrimination declined modestly for seven of the eight models in temporal validation using 2012–2019 records (n = 1,533) for training and 2020–2023 records (n = 563) for testing. Across all eight models, AUCs ranged from 0.665 to 0.689 (Table 4). All models underestimated the proportion of fatal records in the later period. The mean predicted risk ranged from 42.2% to 46.0%, whereas 53.6% of records were fatal. Temporal calibration slopes ranged from 0.60 for the multilayer perceptron to 0.92 for histogram gradient boosting, indicating that predictions were also somewhat too extreme. In leave-one-state-out validation, pooled AUCs ranged from 0.673 to 0.692, close to the cross-validated estimates. For the baseline model, single-state AUCs ranged from 0.695 to 0.712 in six states. Nebraska was the exception (AUC 0.619; calibration slope 0.46), although the precision of this state-specific estimate is unclear.

**Table 4.**
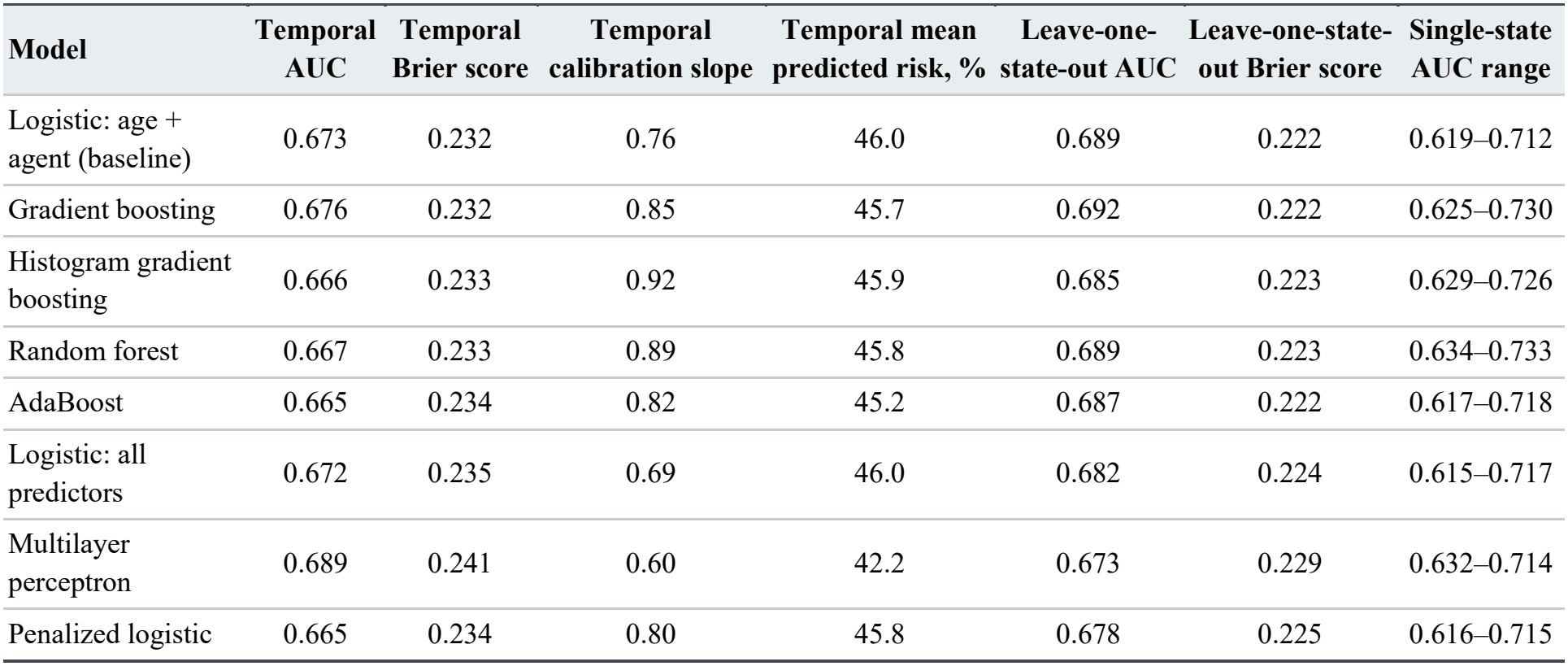
Temporal validation (trained on 2012–2019, n = 1,533; tested on 2020–2023, n = 563) and leave-one-state-out validation of prediction models.

Associations for travel time and tower distance were stable across all sensitivity analyses (Appendix A, Table A2). Adjusted odds ratios ranged from 1.02 to 1.06 for travel time and from 0.99 to 1.03 for tower distance, and no analysis showed a significant access association. The age association was also consistent (aOR 1.16–1.20), except when imputed ages were deliberately shifted, which changed the estimate to 1.10 (10 years older) and 1.22 (10 years younger) without altering the access results. Estimates for injury agents were more sensitive. Complete-case analysis produced larger odds ratios for grain bin (6.37 vs. 4.16) and entanglement incidents (2.56 vs. 1.41), and the joint test for state was significant in complete cases (p = 0.007) but not in the primary analysis (p = 0.298). Adjusting for the number of people involved attenuated the estimates for tractor (3.42 to 2.42) and entanglement incidents (1.41 to 0.99), consistent with the observation that multi-person incidents were predominantly non-fatal. Retaining one record per incident had a similar but smaller effect. The main findings were similar after excluding the six same-accident pairs or the records located only to a county.

## 4. Discussion

In this seven-state study of reported agricultural injuries, older age, injury agent, and weekend occurrence were associated with death. Modeled EMS/hospital travel time, cell tower distance, and nearest agricultural land cover showed no significant association with death after adjustment, and they did not improve prediction. A two-variable logistic model using age and injury agent had a cross-validated AUC similar to those of more complex machine learning models. The estimates for some injury agents and the joint test for state differed between the complete-case and imputed analyses.

The absence of a detectable access association should be interpreted carefully. It does not show that emergency response is unimportant. Byrne et al. (2019) found that longer county-level EMS response times were associated with higher motor vehicle crash mortality, and rural systems face well-documented delays (Alruwaili & Alanazy, 2022; Miller et al., 2020). Moreover, statewide trauma-registry evidence from Iowa indicates that severely injured farmers experience longer intervals to definitive trauma care than other severely injured workers, even after adjustment for rurality, with the adjusted delay most pronounced during the first hour after injury (Swanton et al., 2020). Our study measured a different construct. We used modeled potential travel time from a reported town or county to the nearest facility, rather than the actual interval between injury and care.

Several explanations may account for the null finding. First, location imprecision can misclassify access, particularly in rural areas where a town point may be far from the field or farmstead where an injury occurred (Healy & Gilliland, 2012; Kinnee et al., 2020). Such error could attenuate associations, although the direction of bias is uncertain. By contrast, a Philadelphia study that used the coordinates of each shooting found that every additional minute of predicted ground transport time was associated with higher odds of death (Byrne et al., 2022), suggesting that modeled access can be informative when incident locations are precise.

Second, modeled travel time omits the delays most specific to agricultural work, including time to discovery, time to call for help, volunteer EMS mobilization, and difficult field access (Etienne et al., 2023). Third, tower distance is only a proxy for usable cellular service, because terrain, carrier coverage, and tower technology are not captured. Fourth, many severe agricultural injuries may be immediately fatal or unsurvivable regardless of response time, which would limit the observable effect of access. The data did not include injury severity or time of death, so this explanation could not be tested. A 10-year analysis from a rural Level I trauma center in Montana found that mortality was associated with injury severity and age rather than with transfer distance or time to arrival (Min et al., 2026).

The confidence intervals are also informative. For each additional 10 minutes of modeled travel time, the 95% confidence interval was compatible with odds of death ranging from 6% lower to 18% higher. This interval does not bound the association with actual response time. The association between older age and death is consistent with evidence of greater occupational fatality risk among older workers (Smith & Pegula, 2020) and with the age pattern in our earlier regional analysis (Duran et al., 2026a). Older farmers may have reduced physiological reserve and more comorbidity, although these factors were not measured here.

The odds of death varied substantially by injury agent. Skid-loader, grain bin, ATV/UTV, livestock, and tractor incidents had substantially higher odds of death than roadway incidents, in line with literature describing the lethality of machinery, rollover, and entrapment events (Helmkamp et al., 2010; Issa et al., 2016; Myers & Hendricks, 2010). The skid-loader estimate was imprecise because only 37 records were available. These findings support prevention focused on specific high-consequence mechanisms, such as rollover protection, safe machine operation, and grain entry controls.

Weekend incidents had 32% higher odds of death. This finding was not hypothesized in advance and should be regarded as exploratory. Possible explanations include differences in staffing, supervision, task type, the people involved, emergency coverage, or news reporting. Further work with detailed activity and response data is needed.

In county-grouped cross-validation, no machine learning model had a higher AUC than the two-variable logistic model. This result agrees with a systematic review that found no performance benefit for machine learning over logistic regression in comparisons at low risk of bias (Christodoulou et al., 2019), and with a survey-based analysis of injury occurrence among female agricultural operators in which XGBoost and logistic regression generally agreed (Beseler & Rautiainen, 2025). A recent occupational study with temporal validation likewise found that no machine learning model was uniformly superior to penalized logistic regression for predicting prolonged work disability after occupational injury (Fernández Laviada et al., 2026).

Our study extends that comparison to fatal outcome prediction in reported agricultural injuries while incorporating geospatial access linkage, multiple imputation, nested county-grouped validation, and calibration assessment. Discrimination was also similar to the AUC of approximately 0.69 reported for several ensemble models in our previous study of a different news-derived dataset (Mermer et al., 2026a). It contrasts with our earlier AgInjuryNews analysis, in which ensemble models outperformed linear classifiers (Mermer et al., 2026b); that study used a different dataset, outcome balance, and validation design, without county-grouped folds, imputation, or calibration assessment, which may explain the difference. Together, these findings suggest that performance may be limited more by the information available in surveillance records than by model complexity. Variables such as injury severity, protective equipment, time to discovery, and treatment could offer greater value than additional algorithmic complexity.

For surveillance applications, the simpler model has practical advantages. It is transparent, uses two predictors, and was well calibrated in cross-validation. However, none of the models is suitable for individual-level decision-making. Discrimination was modest, and all models underestimated the proportion of fatal records in 2020–2023. That drift may reflect changes in reporting, case mix, or true fatality patterns, and it reinforces the importance of evaluating calibration and updating models over time (Van Calster et al., 2019).

Age was missing about four times as often in non-fatal as in fatal records. News reports of deaths may contain more personal detail than reports of injuries, which would make missingness dependent on the outcome. A similar pattern appears in a review of youth agricultural injuries reported in U.S. news media, in which 79 of 89 records with missing age were non-fatal (Weichelt et al., 2022). Complete-case analysis raised the fatal share from 49.5% to 57.8%, altered mechanism estimates, and yielded a significant joint test for state only in the complete-case sample. These results illustrate the risk of excluding incomplete records from surveillance analyses (Sterne et al., 2009). Previous machine learning analyses of news-derived agricultural injury data, including our own, analyzed complete records only (Mermer et al., 2026a, 2026b); in one of those datasets, 68% of the retained records were fatal (Mermer et al., 2026a). Here, multiple imputation allowed us to retain incomplete records. Future studies using media-derived injury data should report missingness by outcome and evaluate its effect on their conclusions.

For prevention, the results support continued priority on older agricultural workers and on the machinery and confined-space hazards associated with the highest odds of death. For rural emergency planning, these findings should not be used to discount investment in EMS or communication infrastructure. Rather, they show that area-level proximity measures are insufficient for evaluating these systems. Linking agricultural injury surveillance to EMS run records, trauma registries, and precise incident locations would allow direct evaluation of response intervals and survival. Standardized collection of age, gender, activity, discovery time, and whether the person was alone would also strengthen surveillance. Strengths of this study include its multi-state design, linkage of surveillance records to geospatial infrastructure data, use of multiple imputation, county-clustered inference, and multiple forms of validation. Prediction models were compared with a simple reference model using nested cross-validation, and calibration was reported alongside discrimination.

## 5. Conclusions

Among 2,096 agricultural injury records in seven Midwestern states, older age and injury agent were the principal measurable factors associated with death. Skid-loader, ATV/UTV, grain bin, livestock, and tractor incidents had three to sixteen times the odds of death observed for roadway incidents, and each additional decade of age was associated with 17% higher odds. Weekend occurrence was also associated with higher odds of death (aOR 1.32; 95% CI 1.05–1.65), although this exploratory finding was not hypothesized in advance and requires confirmation. Modeled EMS/hospital travel time, cell tower distance, and nearest agricultural land cover showed no detectable association with death and did not improve prediction.

In cross-validation, a two-variable logistic model using age and injury agent had the highest AUC among eight models, including five machine learning algorithms, and was well calibrated, although all models underestimated the proportion of fatal records in 2020–2023 temporal validation. These results support prevention focused on high-consequence machinery and confined-space hazards and on older agricultural workers. Additionally, age was missing four times as often in non-fatal as in fatal records (33.9% vs. 8.1%), and complete-case analysis yielded different injury-agent odds ratios and a smaller joint p value for state than the imputed analysis. Overall, these findings suggest that in media-derived surveillance data, the information recorded may limit prediction more than the choice of algorithm.

This study has several limitations. First, CS-CASH data are derived from media reports, which favor newsworthy events and capture only part of the non-fatal injury burden, so results describe associations among reported injuries and do not estimate population risk. Second, age was missing far more often for non-fatal than for fatal records, and multiple imputation assumes that these values are missing at random given the observed data. Although access results were robust to shifts in imputed age, residual bias cannot be excluded. Third, geospatial variables were assigned at the reported town or county and may not reflect travel time or cellular coverage at the injury site; the direction and magnitude of any resulting bias are uncertain.

Fourth, infrastructure layers from 2023 and 2024 were applied to incidents from all years, so the opening and closure of facilities and towers were not captured. Fifth, the data lacked clinical severity, actual response times, time to discovery, lone-worker status, and protective equipment use, so residual confounding is likely. Sixth, 22.9% of records were classified as other/unspecified, which limits mechanism-specific interpretation, and the skid-loader estimate rested on only 37 records. Finally, multiple comparisons were not adjusted for, and validation was internal to the seven-state region; calibration drift in 2020–2023 shows that the models should not be used for individual risk estimation without external validation and, if needed, recalibration.

Future work should address these limitations directly. Linking agricultural injury surveillance to EMS run records, such as those of the National Emergency Medical Services Information System, and to trauma registries would allow actual dispatch, response, scene, and transport intervals to be evaluated rather than modeled potential access. Machine learning algorithms that identify agricultural injuries in free-text pre-hospital care reports could make such linkage feasible at scale (Scott et al., 2021). Injury-site coordinates or farm parcel locations, time-matched infrastructure layers, and carrier coverage maps would provide more accurate measures of emergency and communication access. Surveillance protocols should consistently record age, gender, activity, time of discovery, whether the person was working alone, and injury severity, and studies using media-derived data should report missingness by outcome. With richer and larger datasets, future studies could test whether access matters for mechanisms in which survival depends on rapid rescue, such as entanglement and grain engulfment. Finally, models should be externally validated in other regions and surveillance systems, such as AgInjuryNews, and recalibrated periodically to account for changes in reporting and case mix.

## Author contributions

**O.M.:** conceptualization, methodology, formal analysis, validation, and writing—original draft preparation; **A.Z.:** methodology, data curation, software, and visualization; **I.D.:** writing—review and editing, validation, supervision, project administration. All authors have read and agreed to this version of the manuscript.

## Data Availability

State-level reports are available from the Central States Center for Agricultural Safety and Health Enhanced Farm and Agricultural Injury Media Monitoring Program at https://www.unmc.edu/publichealth/cscash/resources/fatalities-injuries-by-state.html.

## Acknowledgments

The authors thank Ege Duran from Hydroinformatics Lab at Tulane University for his valuable contributions.

## Appendix A

**Table A1.** Prediction models, fixed settings, and hyperparameter search spaces.

| **Model** | **Predictors** | **Fixed settings** | **Hyperparameters tuned<br>(search space)** |
|---|---|---|---|
| Baseline logistic regression | Age, injury agent | Unpenalized | None |
| Full logistic regression | All nine predictors | Unpenalized | None |
| Penalized logistic regression | All nine predictors | L2 penalty | Inverse regularization strength: 0.01, 0.03, 0.1, 0.3, 1, 3, 10 |
| Random forest | All nine predictors | 200 trees | Maximum depth: 3, 5, 8, unlimited; minimum leaf size: 2, 5, 10, 20; predictors per split: square root, 30%, 50% |
| Gradient boosting | All nine predictors | Log-loss | Trees: 50, 100, 200, 300; learning rate: 0.01, 0.03, 0.05, 0.1; depth: 1, 2, 3; subsample: 0.70, 0.85, 1.0 |
| Histogram gradient boosting | All nine predictors | Log-loss; binned predictors | Iterations: 50, 100, 200; learning rate: 0.01, 0.03, 0.05, 0.1; maximum leaves: 3, 7, 15; L2 penalty: 0, 0.1, 1, 10 |
| AdaBoost | All nine predictors | Decision stumps | Learners: 50, 100, 200, 300; learning rate: 0.03, 0.1, 0.3, 1.0 |
| Multilayer perceptron | All nine predictors | ReLU activation; Adam optimizer; early stopping; up to 400 epochs | Hidden layers: (16), (32), (32, 16); L2 penalty: 0.0001, 0.001, 0.01, 0.1; initial learning rate: 0.001, 0.003, 0.01 |

**Table A2.** Sensitivity analyses of adjusted odds ratios (95% CI). Agent comparisons use roadway incidents as the reference and are not applicable when roadway incidents are excluded.

| **Analysis** | **Records (fatal)** | **Age, per 10 years** | **Travel time, per 10 min** | **Tower distance, per 5 km** | **Tractor vs roadway** | **Grain bin vs roadway** | **Entanglement vs roadway** | **State joint p** |
|---|---|---|---|---|---|---|---|---|
| Primary: multiple imputation | 2,096 (1,037) | 1.17 (1.11–1.22) | 1.05 (0.94–1.18) | 1.03 (0.93–1.13) | 3.42 (2.57–4.56) | 4.16 (2.75–6.31) | 1.41 (0.89–2.24) | 0.298 |
| Complete cases only | 1,586 (917) | 1.17 (1.11–1.23) | 1.06 (0.92–1.21) | 1.03 (0.91–1.16) | 3.65 (2.63–5.07) | 6.37 (3.82–10.64) | 2.56 (1.54–4.28) | 0.007 |
| Adults aged 18 or older | 1,840 (941) | 1.17 (1.10–1.24) | 1.05 (0.93–1.19) | 1.03 (0.93–1.14) | 3.34 (2.46–4.52) | 4.54 (2.91–7.08) | 1.42 (0.88–2.30) | 0.609 |
| Excluding roadway incidents | 1,483 (873) | 1.20 (1.13–1.27) | 1.05 (0.92–1.19) | 0.99 (0.89–1.11) | n/a | n/a | n/a | 0.168 |
| Excluding county-level locations | 2,045 (1,018) | 1.17 (1.11–1.23) | 1.06 (0.95–1.19) | 1.02 (0.93–1.12) | 3.49 (2.60–4.68) | 4.15 (2.74–6.29) | 1.44 (0.91–2.30) | 0.361 |
| Hospital travel time only | 2,096 (1,037) | 1.17 (1.11–1.22) | 1.06 (0.95–1.18) | 1.03 (0.93–1.13) | 3.42 (2.57–4.56) | 4.16 (2.74–6.31) | 1.41 (0.89–2.23) | 0.294 |
| Adjusted for number of people involved | 2,096 (1,037) | 1.16 (1.11–1.22) | 1.05 (0.93–1.18) | 1.03 (0.94–1.14) | 2.42 (1.80–3.26) | 3.04 (1.98–4.66) | 0.99 (0.61–1.60) | 0.184 |
| One record per incident | 1,925 (1,008) | 1.17 (1.11–1.23) | 1.02 (0.91–1.15) | 1.03 (0.94–1.13) | 2.82 (2.11–3.77) | 3.38 (2.22–5.15) | 1.11 (0.70–1.76) | 0.221 |
| Excluding same-accident pairs with matching age and gender | 2,084 (1,031) | 1.17 (1.11–1.23) | 1.05 (0.94–1.18) | 1.03 (0.94–1.13) | 3.44 (2.58–4.59) | 4.18 (2.75–6.33) | 1.42 (0.89–2.25) | 0.286 |
| Missing ages assumed 10 years older | 2,096 (1,037) | 1.10 (1.05–1.16) | 1.06 (0.95–1.18) | 1.03 (0.93–1.13) | 3.55 (2.67–4.72) | 4.13 (2.73–6.26) | 1.30 (0.82–2.06) | 0.297 |
| Missing ages assumed 10 years younger | 2,096 (1,037) | 1.22 (1.17–1.28) | 1.05 (0.94–1.18) | 1.03 (0.93–1.13) | 3.31 (2.47–4.43) | 4.22 (2.78–6.41) | 1.52 (0.96–2.42) | 0.264 |

